# Epidemiological Relevance of Dengue and Environmental Variables: A Geospatial Study in Kolhapur District, India

**DOI:** 10.64898/2026.12.22.26371316

**Authors:** Shruti Nalin Ganbote, Prashant Kandwal, Hitesh Supe, Saurabh Singh, Ram Avtar

## Abstract

Dengue fever remains a major public health concern in India, particularly in environmentally heterogeneous districts such as Kolhapur, Maharashtra. This study investigated the spatiotemporal distribution of dengue and its association with environmental and socioeconomic factors across 12 talukas from 2015 to 2021 using 6,040 laboratory-confirmed dengue cases integrated with satellite-derived and ancillary variables, including the Normalized Difference Vegetation Index (NDVI), Modified Normalized Difference Water Index (MNDWI), daytime and nighttime land surface temperature (LST), precipitation, population density, and night-time light intensity (NTL). An exploratory geospatial framework combining Spearman correlation, point density, and hotspot analysis was applied to examine temporal patterns, spatial clustering, and environmental associations. Dengue cases increased from 111 in 2015 to major outbreak peaks in 2018 (1,991 cases) and 2019 (2,002 cases), followed by a decline in 2020 and 2021 (574 and 575 cases, respectively). Cases were concentrated mainly during the monsoon and post-monsoon months. The 20–30-year age group recorded the highest number of cases, and males accounted for 62% of reported infections. Spatially, urban talukas, particularly Karveer, remained persistent hotspots, although several non-urban talukas also showed increasing case occurrence over time. Correlation analysis showed positive associations of dengue with NTL, MNDWI, and nighttime LST, whereas NDVI and annual precipitation showed negative associations; monthly precipitation showed a positive relationship with dengue occurrence. These findings indicate that dengue occurrence in Kolhapur is associated with interacting climatic, hydrological, and urbanization-related conditions. Although the framework is exploratory, the study demonstrates the value of integrating surveillance data with geospatial indicators to support localized dengue surveillance and targeted vector-control planning.

## 1. Introduction

Dengue fever is a major mosquito-borne viral disease widely prevalent in tropical and subtropical regions(Schaefer et al., 2026). It is primarily transmitted through the bites of infected mosquitoes, predominantly *Aedes aegypti* and *Aedes albopictus* (Lambrechts et al., 2010).The disease has expanded rapidly over recent decades due to increasing urbanization, climate variability, human mobility, and land-use changes, particularly in densely populated tropical regions where mosquito breeding habitats are abundant(Bhatt et al., 2013; Messina et al., 2019).

In the absence of highly effective antiviral treatment, dengue prevention continues to rely largely on vector control, source reduction, and environmental management, making spatial understanding of transmission risk critically important(Gubler, 2011).

Recent advances in remote sensing and geospatial epidemiology have demonstrated that satellite-derived environmental indicators can effectively support dengue risk assessment by capturing climatic and land-surface conditions associated with mosquito breeding. Variables such as the Normalized Difference Vegetation Index (NDVI), Modified Normalized Difference Water Index (MNDWI), land surface temperature (LST), rainfall, and socioeconomic proxies such as night-time light intensity have increasingly been applied to identify environmentally favorable conditions and transmission hotspots (Li et al., 2020; Sarma et al., 2022). Recent geospatial studies further support the value of environmental monitoring for health-risk assessment in South Asian settings.Rehman et al., 2024 mapped dengue fever prevalence in Lahore, Pakistan, and showed that geo-climatic factors such as NDVI, NDWI, population density, precipitation, and land surface temperature were useful for identifying risk-prone areas. Likewise, Naqvi et al., 2019 reported that rainfall and temperature variability created dengue-supporting environmental conditions in Lahore, highlighting the importance of climatic controls in dengue transmission. Although not dengue-specific, Nasar-u-Minallah et al., 2024 demonstrated how multi-source geospatial environmental analysis can support public-health-oriented spatial monitoring and regional decision-making, which is also relevant to district-scale health risk assessment. Together, these studies reinforce the importance of integrating satellite-derived environmental indicators with spatial analysis for understanding disease risk and improving localized surveillance frameworks.

The broader value of such geospatial indicators has also been demonstrated in other vector-borne disease studies. Recent research has used remote sensing, GIS, and machine-learning approaches to map malaria-prone areas, zoonotic cutaneous leishmaniasis risk, and mosquito-borne disease risk zones by combining vegetation, moisture, water, and temperature-related variables with spatial analysis. These studies highlight the wider applicability of satellite-derived environmental variables for identifying ecologically suitable conditions for vector survival and guiding targeted public health interventions In dengue-specific studies, remotely sensed environmental variables have shown strong predictive value in different ecological settings. In central India, Sarma et al. (2022) demonstrated significant relationships between dengue incidence and remotely sensed climatic and environmental variables, while studies from other tropical regions have also emphasized the importance of vegetation cover, water availability, urbanization intensity, and socioeconomic heterogeneity in shaping dengue transmission dynamics(Li et al., 2020).

Kolhapur district, located in Maharashtra, India, represents a particularly relevant environmental setting for such analysis because of its monsoon-dominated climate, recurrent flooding, heterogeneous urban-rural structure, extensive surface drainage dependence, and the presence of both natural and artificial water storage systems. These conditions collectively create dynamic ecological environments suitable for mosquito proliferation(Jagtap et al., 2009; Sathe, 2011). Previous investigations have also documented the presence of medically important mosquito genera in the region, further supporting the relevance of environmental monitoring for dengue risk interpretation (Sathe, 2011). In addition, recurrent flooding and seasonal water accumulation may further modify local breeding environments and increase the importance of spatial environmental monitoring in the district.

Official health records indicate a fluctuating dengue incidence in recent years, with 1991 and 2002 laboratory-confirmed cases reported in 2018 and 2019, respectively, followed by a sharp decline to 574 cases in 2020. This reduction may reflect diagnostic overlap or surveillance disruption during COVID-19, given the similarity of symptoms between the two infections(Rahman & Rahman, 2020). Despite such fluctuations, district-level spatial heterogeneity remains insufficiently explored, particularly at the taluka scale, where environmental and socioeconomic differences may strongly influence transmission patterns.

Although previous studies have demonstrated the utility of remote sensing for dengue analysis, there remains limited district-scale evidence from India integrating multiple satellite-derived environmental indicators together with socioeconomic proxies such as night-time lights for hotspot identification using geocoded dengue surveillance data. In particular, few studies have examined how climatic variables, vegetation, surface water, urbanization intensity, and population-related proxies interact simultaneously in a flood-prone district with strong environmental gradients such as Kolhapur(Sarma et al., 2022) . This study is novel in integrating geocoded laboratory-confirmed dengue records with remotely sensed environmental variables and a socioeconomic urbanization proxy, namely night-time light intensity, to examine taluka-level dengue heterogeneity in Kolhapur district.

Accordingly, the present study investigates the spatiotemporal distribution of dengue incidence in Kolhapur district from 2015 to 2021 by integrating laboratory-confirmed dengue records with land surface temperature, vegetation cover, precipitation, water-related indices, population density, and night-time light intensity derived from remote sensing and ancillary datasets. The specific objectives of the study are: (i) to identify taluka-level dengue hotspots using geocoded surveillance data; (ii) to examine the associations between dengue incidence and selected climatic, environmental, and socioeconomic variables; and (iii) to develop a district-scale geospatial framework to support localized dengue surveillance and vector-control planning in environmentally heterogeneous regions. The remainder of the paper is organized as follows: Section 2 describes the study area, datasets, and analytical methods; Section 3 presents the results; Section 4 discusses the findings in relation to previous studies and outlines uncertainties, limitations, and future directions; and Section 5 concludes the study.

## 2. Materials and Methods

### 2.1 Study Area

Kolhapur district is located in the southwestern part of Maharashtra, India, around 16°41′ N latitude and 74°14′ E longitude (History | Kolhapur.Gov.in | India, 2025). Figure 1 shows the location of the study area, which comprises 12 talukas: Karveer, Kagal, Panhala, Shahuwadi, Hatkanangale, Shirol, Radhanagri, Bhudargad, Gadhinglaj, Gaganbawda, Ajara, and Chandgad. As per the 2011 Census, the district had a population of 3,876,001, including 1,980,658 males and 1,895,343 females. The Panchaganga River system, formed by the confluence of the Kumbhi, Kasari, Tulshi, Dhamani, and Bhogawati rivers, is a major hydrological feature of the region. Surface drainage plays an important role in the local hydrological setting, and seasonal water accumulation in built-up areas may contribute to environmentally favorable conditions for mosquito breeding.

**Figure 1.**
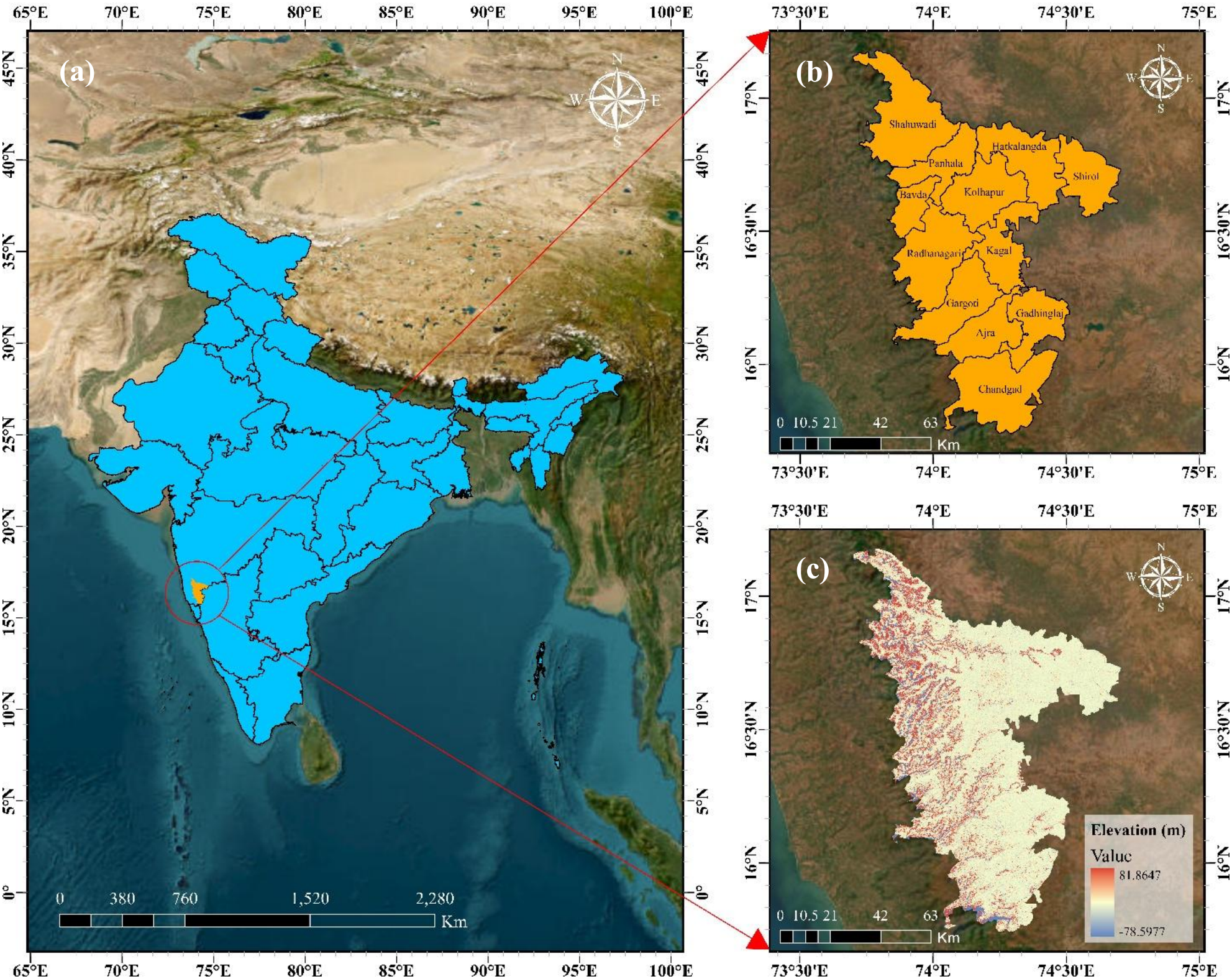
Location and physiographic setting of Kolhapur district, Maharashtra, India. (a) Geographic location of the study area within India, (b) taluka boundaries of Kolhapur district, and (c) elevation distribution across the district. The figure shows the spatial extent, administrative divisions, and topographic variability of the study area relevant to dengue-environment analysis.

The district also exhibits marked topographic variability, with relatively elevated and forested western parts associated with the Sahyadri/Western Ghats and comparatively lower-lying cultivated and urbanized areas elsewhere. This physiographic heterogeneity influences runoff, drainage behavior, and surface water accumulation, all of which are relevant to mosquito habitat formation and should be reflected in the elevation map in Figure 1. Kolhapur district is described officially as being associated with the Panchganga River and the surrounding Sahyadri mountain ranges.

Kolhapur has a temperate climate with three distinct seasons: summer (March to May), monsoon (June to October), and winter (November to February)(Kumar et al., 2025). The district experiences substantial monsoonal rainfall and seasonal humidity variation, with the monsoon period playing a major role in shaping surface water conditions, flood occurrence, and temporary breeding habitats. These hydro-climatic characteristics are particularly relevant for dengue transmission because they may influence local mosquito proliferation and seasonal disease dynamics.

Land-use patterns in the district are also heterogeneous, with agriculture occupying a major proportion of the area, forest cover concentrated mainly in the western parts, and mixed rural–urban settlements distributed across the district(Ubale & Patil, 2023). Such variation in land cover and settlement structure further supports the suitability of Kolhapur for examining spatial relationships between dengue incidence and environmental conditions.

### 2.2 Dengue Case Data

This study utilized laboratory-confirmed dengue case records from January 1, 2015, to December 31, 2021, obtained from the District Malaria Office, Kolhapur. A total of 6,040 cases were reported across all 12 tahsils during this period. The dataset included demographic and epidemiological details such as age, gender, residential address, name of the reporting hospital, and notification date. Additionally, it recorded the name of the primary health center, municipality, tahsil, the laboratory where testing was conducted, and the type of diagnostic test used.

To facilitate spatial analysis, patient addresses were geocoded using Google Earth Pro to generate precise spatial coordinates. Geocoding was performed using the most specific location information available in the surveillance records, including village, locality, municipality, and health-center-linked address descriptions where full postal addresses were unavailable. Because the quality and completeness of address records varied among cases, some degree of positional uncertainty may exist, particularly in rural settings. However, the subsequent epidemiological analysis was conducted primarily at the taluka scale, which reduced the influence of minor geocoding errors on the broader spatial interpretation.

The spatial distribution of these cases, predominantly clustered in urbanized regions, is presented in Figure. 2. All personal identifiers were removed prior to analysis to ensure data anonymization and maintain ethical compliance. Only anonymized geographic coordinates derived from official surveillance records were used for spatial analysis, and no personally identifiable information was retained in the analytical dataset.

**Fig. 2.**
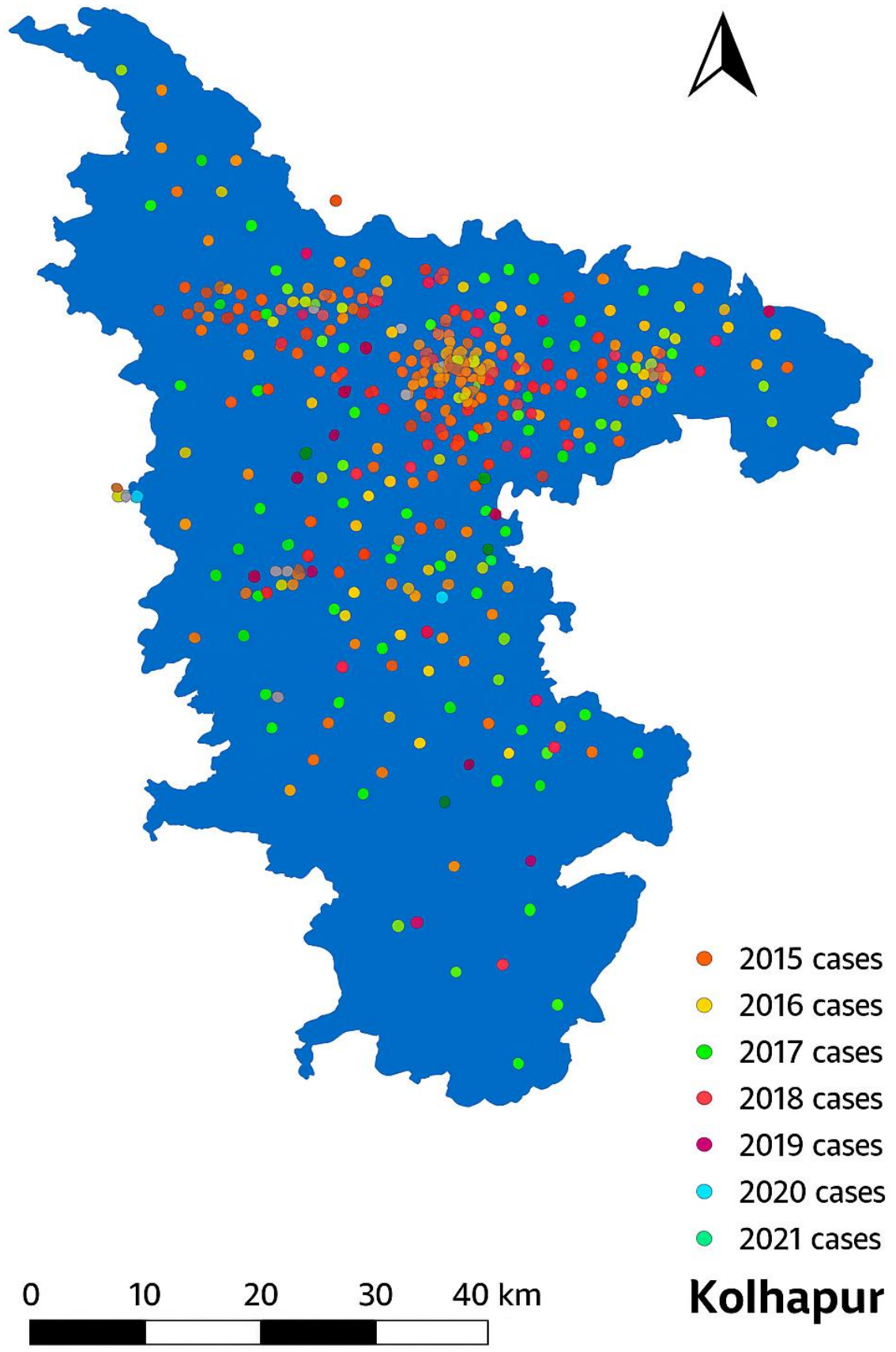
Distribution of dengue cases from 2015 to 2021 in Kolhapur.

### 2.3 Environmental and Socioeconomic Variables

This study incorporated multiple environmental and socioeconomic variables to investigate their association with dengue incidence across the Kolhapur district (Table 1). The environmental variables included the Normalized Difference Vegetation Index (NDVI) (Figure 3a), daytime Land Surface Temperature (LSTD) (Figure 3b), nighttime Land Surface Temperature (LSTN) (Figure. 3c), Modified Normalized Difference Water Index (MNDWI) (Figure 3d), precipitation (Figure 3f) and dengue case point density (Figure. 3g). The socioeconomic variables included night-time light intensity (NTL) (Figure 3e) and population density (PD). These variables were selected because they represent major environmental and anthropogenic conditions known to influence mosquito habitat suitability and dengue transmission, including vegetation cover, surface water availability, thermal conditions, rainfall variability, population concentration, and urbanization intensity.

**Fig. 3.**
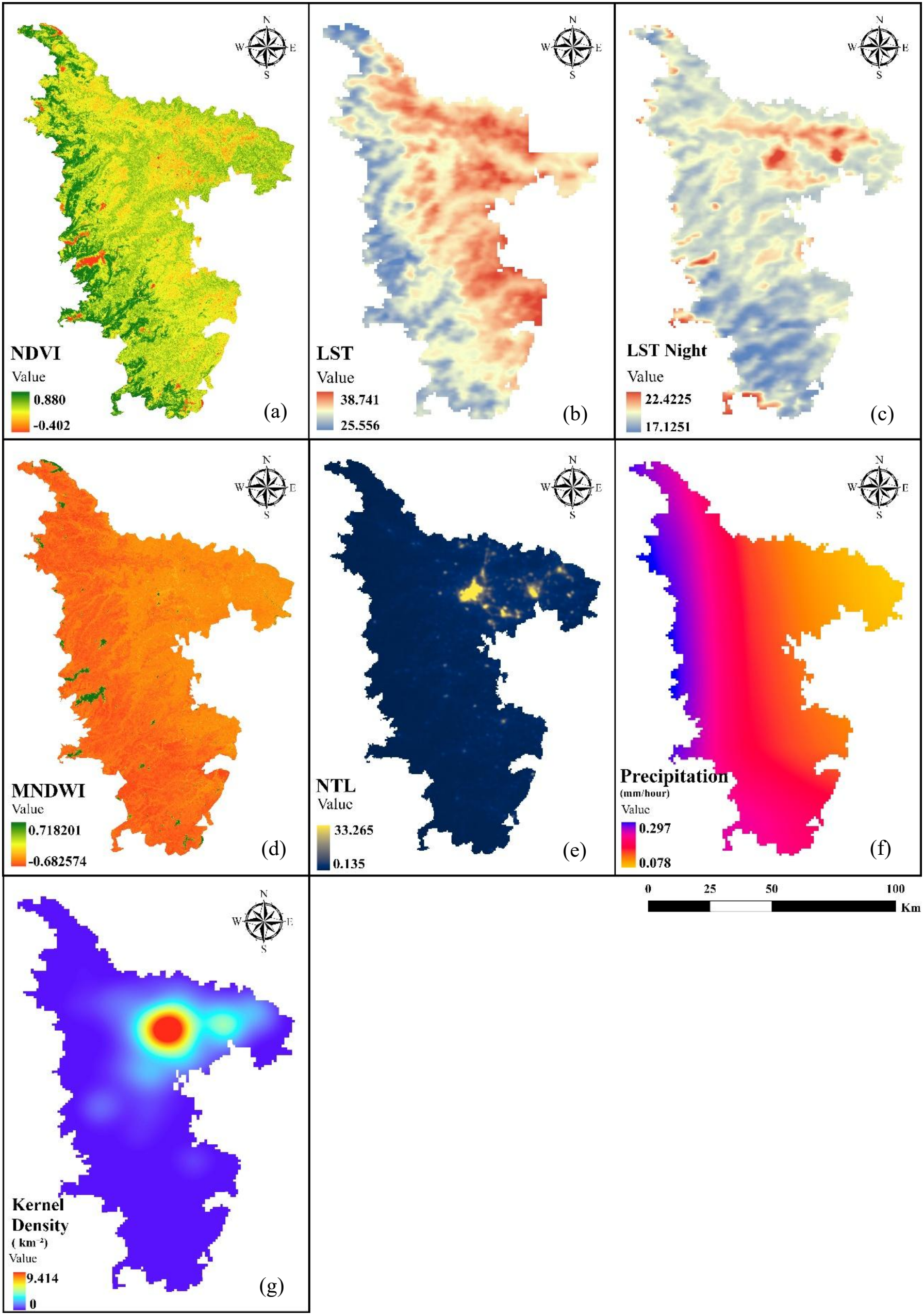
Spatial distribution of environmental and socioeconomic variables in Kolhapur district for 2018. Panels represent: (a) Normalized Difference Vegetation Index (NDVI), (b) daytime land surface temperature (LSTD), (c) night-time land surface temperature (LSTN), (d) Modified Normalized Difference Water Index (MNDWI), (e) night-time light (NTL) intensity, (f) precipitation and (g) dengue case point density. These maps provide spatial context for examining the association between dengue incidence and environmental as well as socioeconomic conditions across the district.

**Table 1.** List of available datasets used and their parameters.

| No. | Dataset | Variable | Spatial Resolution | Temporal Resolution | Data Period Used | Source |
|---|---|---|---|---|---|---|
| 1 | Landsat 8 Surface Reflectance | NDVI, MNDWI | 30 m | Scene-based / annual composite | 2015–2021 | USGS / Google Earth Engine |
| 2 | MODIS MOD11A1 | LSTD, LSTN | 1 km | Daily / annual mean | 2015–2021 | NASA LP DAAC |
| 3 | TRMM 3B43 | Precipitation | 0.25° | Monthly / annual aggregate | 2015–2021 | NASA GES DISC |
| 4 | VIIRS Day/Night Band Monthly Composite | NTL | ~463.83 m | Monthly / annual representation | 2015–2021 | NOAA / Earth Observation Group |
| 5 | GPWv4 Revision 11 | Population Density | 30 arc-second (~1 km) | Multi-year static grids | Closest available year used | NASA SEDAC / CIESIN |
| 6 | District Malaria Office, Kolhapur | Laboratory-confirmed dengue cases | Point data | Case/date records | 2015–2021 | Official surveillance records |
| 7 | Derived ArcGIS layer | Dengue case point density | 1 km output grid / chosen neighborhood | Annual | 2015–2021 | Derived from geocoded dengue case data |

NDVI and MNDWI were derived from Landsat 8 surface reflectance imagery. NDVI was used as a proxy for vegetation cover, while MNDWI was used to indicate relative surface water presence. These variables were included because vegetation and standing water conditions may influence mosquito habitat suitability and local dengue transmission patterns.

LSTD and LSTN were obtained from the MODIS MOD11A1 daily land surface temperature product, which provides daily observations at 1 km spatial resolution. Annual mean daytime and nighttime LST values were calculated for each study year to compare annual thermal conditions with annual dengue incidence.

Precipitation data were derived from the TRMM 3B43 product. Monthly precipitation was used for comparison with monthly dengue trends, while annual precipitation summaries were calculated from the corresponding monthly values for year-wise analysis. Because rainfall can influence mosquito breeding at seasonal scale, both monthly and annual precipitation metrics were considered in the study.

Population density data were obtained from the Gridded Population of the World Version 4 (GPWv4), Revision 11, available at approximately 30 arc-second spatial resolution. For each study year, the closest available population dataset was used for analysis.

Night-time light (NTL) intensity was derived from VIIRS Day/Night Band (DNB) monthly composite radiance data and was used as a proxy for human activity and urbanization intensity. Monthly VIIRS DNB composites provide average nighttime radiance observations and are commonly used to represent spatial patterns of settlement intensity and human activity.

All spatial datasets were harmonized to a common 1 km grid and clipped to the administrative boundary of Kolhapur district. The 1 km grid was adopted because several core datasets used in the study, particularly MODIS land surface temperature and GPWv4 population density, are available at or near this spatial resolution. Harmonizing all variables to a common grid enabled consistent spatial comparison and integration across environmental and socioeconomic layers while maintaining district-scale analytical comparability.

Data preprocessing was conducted in Google Earth Engine (GEE), and subsequent spatial analyses were performed in ArcGIS and R (version 4.2.2). The Point Density tool in ArcGIS was used to evaluate the spatial concentration of dengue cases. All panels presented in Figure 3 (a-g) correspond to the year 2018, while analogous yearly maps for 2015–2020 are provided in the Supplementary Information.

Night-time light (NTL) intensity was derived from VIIRS Day/Night Band (DNB) monthly composite radiance data and was used as a proxy for human activity and urbanization intensity. Monthly VIIRS DNB composites provide average nighttime radiance observations and are commonly used to represent spatial patterns of settlement intensity and human activity.

All spatial datasets were harmonized to a common 1 km grid and clipped to the administrative boundary of Kolhapur district. The 1 km grid was adopted because several core datasets used in the study, particularly MODIS land surface temperature and GPWv4 population density, are available at or near this spatial resolution. Harmonizing all variables to a common grid enabled consistent spatial comparison and integration across environmental and socioeconomic layers while maintaining district-scale analytical comparability.

Data preprocessing was conducted in Google Earth Engine (GEE), and subsequent spatial analyses were performed in ArcGIS Pro and R (version 4.2.2). The Point Density tool in ArcGIS was used to evaluate the spatial concentration of dengue cases. All panels presented in Figure. 3 (a–g) correspond to the year 2018, while analogous yearly maps for 2015–2020 are provided in the Supplementary Information.

### 2.4 Data Analysis

A schematic overview of the analytical workflow adopted in this study is presented in Figure. 4. Dengue case data were obtained from the Kolhapur District Malaria Office, representing monthly case counts for each taluka. Environmental and socioeconomic variables were compiled through the integration of remote sensing and public datasets. Specifically, NDVI, MNDWI, and Land Surface Temperature (LST) (both daytime and nighttime) were derived from Landsat 8 and MODIS satellite products. Precipitation data were sourced from the Tropical Rainfall Measuring Mission (TRMM) product. Socioeconomic indicators, including Night-Time Light (NTL) and Population Density, were retrieved from the VIIRS Day/Night Band (DNB) and the Gridded Population of the World Version 4 (GPWv4) datasets, respectively.

**Figure. 4.**
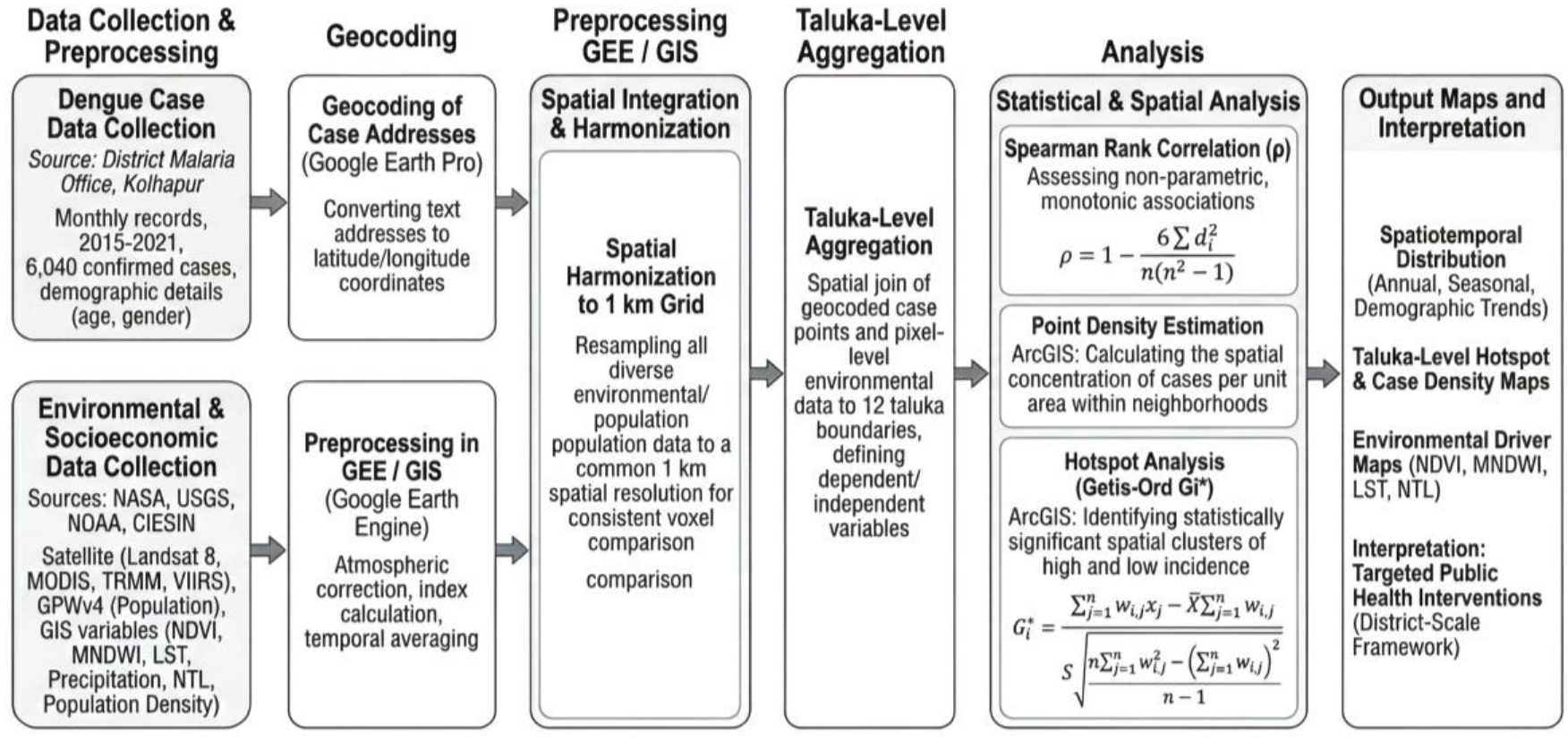
Methodological flowchart showing the analytical framework adopted in the study.

To geolocate individual dengue cases, addresses were geocoded into geographic coordinates using Google Earth Pro. The spatial unit of analysis was the taluka level, with monthly dengue case counts used as the primary dependent variable. The overall workflow involved dengue case compilation, address geocoding, extraction and harmonization of environmental and socioeconomic variables, spatial aggregation to a common grid, and subsequent taluka-level statistical and hotspot analyses.

To assess associations between environmental/socioeconomic variables and dengue incidence, bivariate correlation analyses were performed using the Spearman rank correlation method. This non-parametric method was used to evaluate the strength and direction of monotonic associations between dengue incidence and the selected environmental and socioeconomic variables.

Spearman correlation was selected as an exploratory approach because several variables showed non-normal distribution patterns and the primary objective at this stage was to identify monotonic associations between dengue incidence and environmental indicators. More advanced multivariate or regression-based modelling approaches may further refine the combined effects of climatic and socioeconomic drivers and are therefore acknowledged as an important direction for future work.. Temporal lag effects between dengue incidence and environmental variables were not explicitly modelled in the present analysis. The study primarily focused on annual associations and direct monthly correspondence; therefore, potential delayed effects of rainfall and temperature on dengue transmission should be investigated in future work using lag-based statistical models. Spatial pattern analysis was conducted to examine the distribution and clustering of dengue cases. The Point Density tool in ArcGIS was used to estimate the concentration of dengue cases across the study area by calculating the number of cases per unit area within a defined neighborhood. Additionally, Hot Spot Analysis (Getis-Ord Gi*) was performed to identify statistically significant spatial clusters. This method assigns z-scores to each feature: high positive z-scores indicate clustering of high values (hotspots), while high negative z-scores reflect clustering of low values (cold spots). Statistical significance was determined based on the magnitude of z-scores and associated p-values. Hotspot analysis was conducted at the taluka level using the available administrative units as the spatial features for clustering assessment.

This integrated approach allowed for the simultaneous exploration of temporal patterns, spatial clustering, and correlations with ecological and socioeconomic factors that may influence dengue transmission dynamics in Kolhapur district. The methodological framework was therefore intended as a spatial epidemiological baseline for identifying dominant environmental relationships and hotspot patterns rather than as a fully predictive modelling system.

## 3. Results

### 3.1 Annual and Seasonal Trends in Dengue Incidence in Kolhapur District (2015–2021)

Annual case counts were lowest in 2015 (111 cases) and rose steadily in 2016 (393) and 2017 (394), before surging in 2018 (1,991) and peaking in 2019 (2,002) (Figure. 5 A). This sharp increase during 2018–2019 indicates a major outbreak phase within the study period, with nearly a five-fold increase compared with 2017. The 2019 peak coincided with the severe flood period reported in Kolhapur and neighboring districts during late July to mid-August 2019, although the present study does not establish a direct causal relationship between flooding and dengue incidence. A sharp decline occurred in 2020 (574 cases) and 2021 (575 cases) (Figure. 5a). This reduction may partly reflect surveillance disruption, altered healthcare access, or diagnostic overlap during the COVID-19 period, although these factors were not directly evaluated in the present study. Monthly dengue case distribution across study years showed clear seasonal concentration, with most cases occurring during the monsoon and post-monsoon months (Figure. 5b). Peak monthly incidence varied between years: December peaks were observed in 2015 and 2017, June in 2016, July in 2018 and 2020, and August–November in 2019. The elevated case occurrence during July–November 2018 and August–November 2019 suggests strong seasonal concentration during and after the monsoon period. These findings are consistent with the seasonal concentration of dengue reported in monsoon-influenced tropical settings, although lag-based analysis was not performed in the present study.

**Figure 5.**
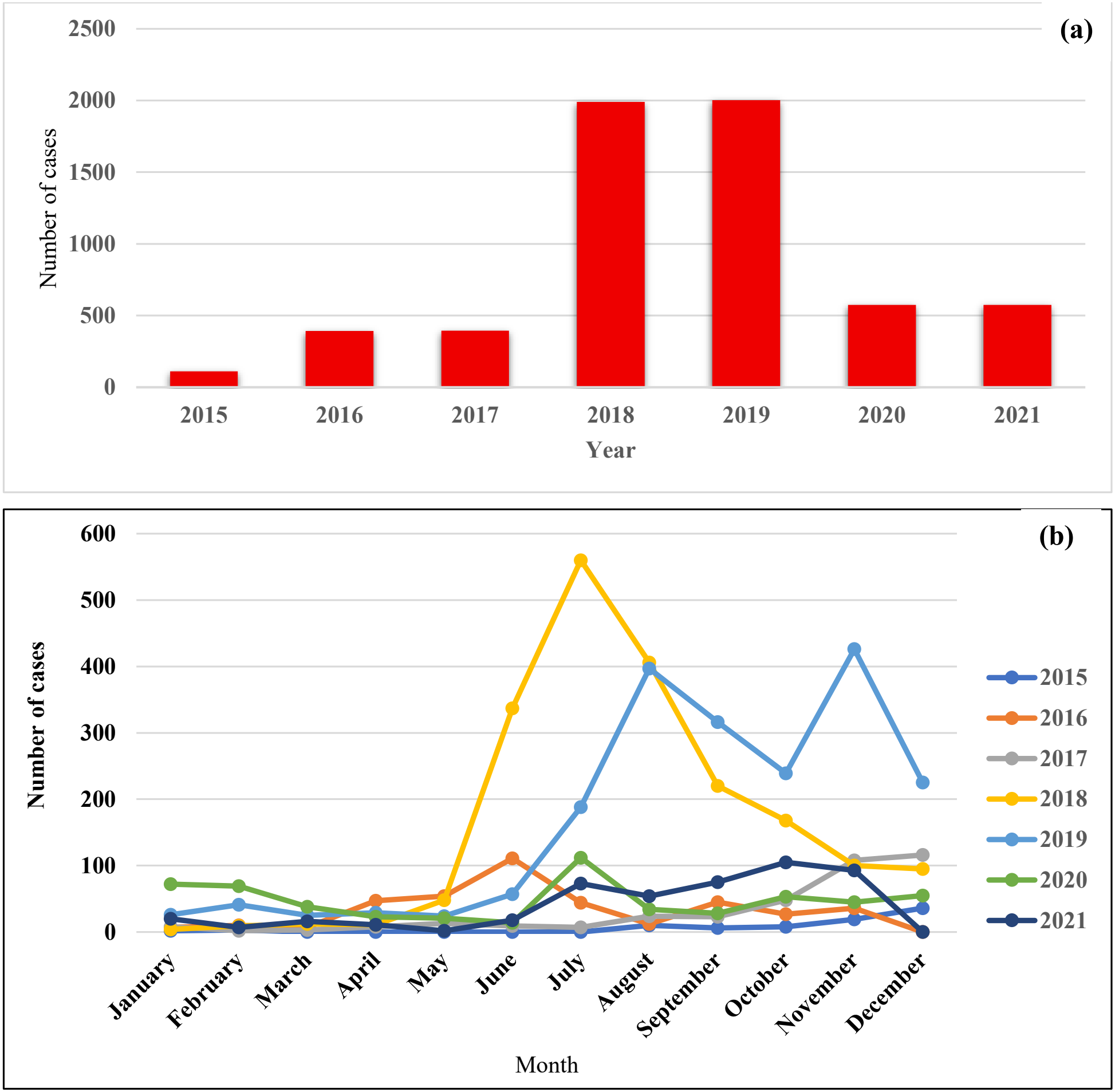
Temporal distribution of reported dengue cases in Kolhapur district from 2015 to 2021: **(a)** annual total dengue cases and **(b)** monthly dengue case distribution across the study period, showing seasonal trends and peak transmission periods. The x-axis represents months of the year, and the y-axis represents the number of reported cases.

### 3.2 Spatial Distribution Across Talukas

From 2015 to 2021, dengue case distribution displayed marked spatial heterogeneity across the talukas of Kolhapur district. Karveer taluka recorded the highest dengue burden during most years, indicating persistent concentration of reported cases in the urban core, except in 2016 and 2021 when Hatkanangale and Panhala, respectively, showed higher case counts (Figure. 6). Several other talukas, including Kagal, Bhudargad, Shahuwadi, and Radhanagri, also recorded substantial case occurrence during specific years. Over time, the distribution of reported cases also extended into non-urban talukas, suggesting that dengue occurrence was not restricted to the principal urban center alone. This pattern may reflect broader environmental and settlement-related differences across the district; however, the present analysis does not directly test the underlying drivers of taluka-level variation. Although hotspot clustering was observed spatially, interpretation should be made cautiously because raw case counts rather than incidence rates were used for taluka comparison.

**Figure 6.**
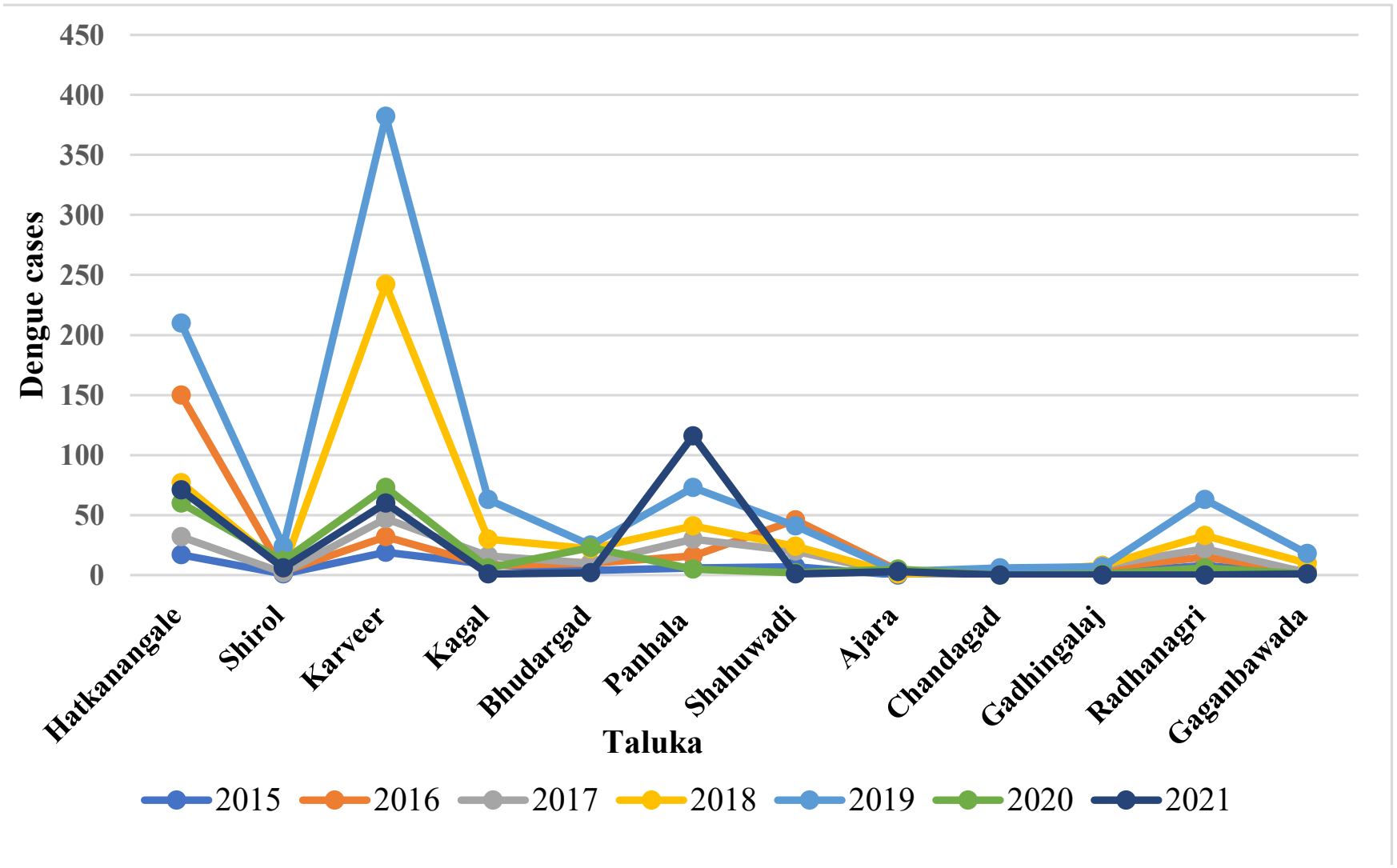
Taluka-wise distribution of dengue cases in Kolhapur district from 2015 to 2021. Bars represent the total number of reported cases recorded in each taluka during the study period.

### 3.3 Demographic Analysis of Dengue Cases

Age-specific analysis of dengue cases for the year 2019 revealed that the 20–30-year age group contributed the highest number of reported dengue cases (542 cases), followed by the 10–20-year age group (460 cases) (Figure. 7a). A more detailed year-wise breakdown from 2015 to 2021, presented in the Supplementary Information (Figure. S7), corroborates this pattern. This age predominance is consistent with previous epidemiological studies, including findings by Haroon et al., 2019, who reported the highest dengue burden among individuals aged 21–40 years. The higher case counts among young adults may reflect greater daytime mobility, occupational exposure, and social activity, although these explanations were not directly evaluated in the present study.

**Figure 7.**
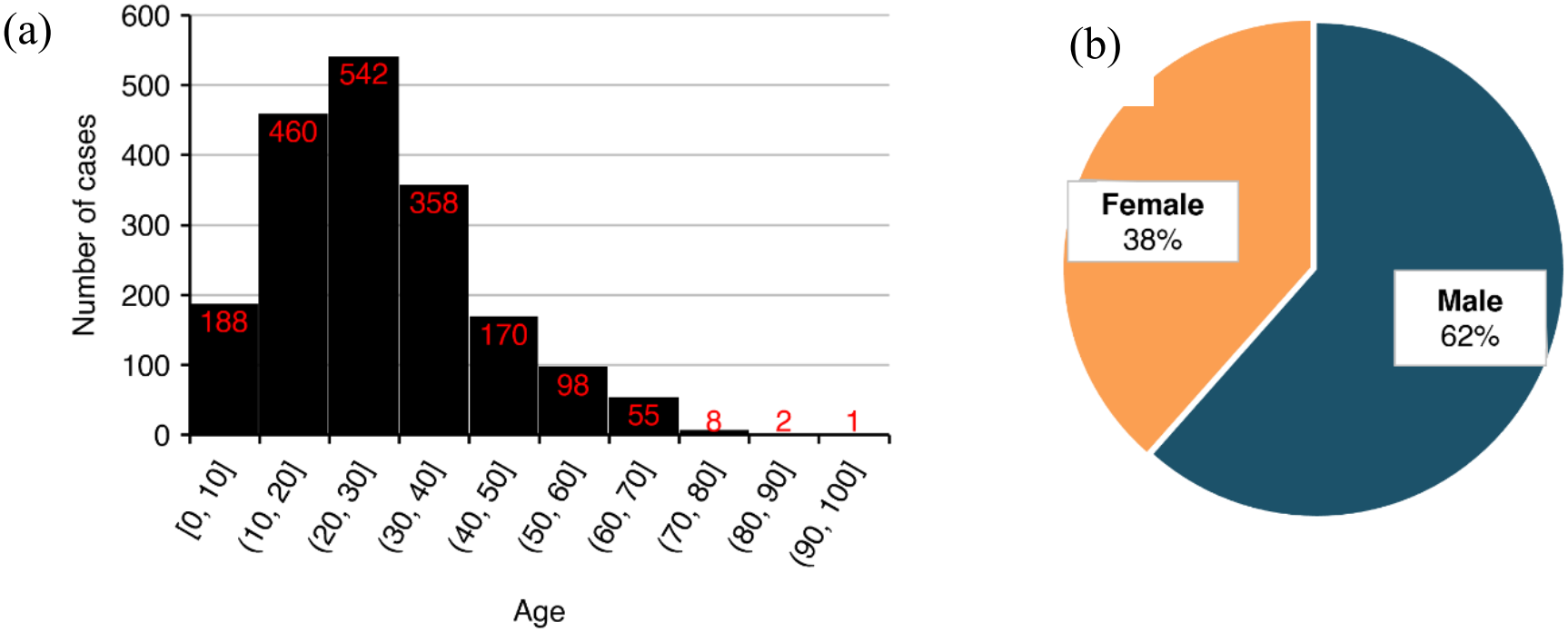
Age-wise (a) and gender-wise (b) distribution of dengue cases in Kolhapur district from 2015 to 2021. Panel (a) shows the number of reported cases across different age groups, while panel (b) shows the proportion of cases among male and female patients.

Gender-wise distribution from 2015 to 2021 showed persistent male predominance, with males accounting for 62% of reported cases and females 38% (Figure. 7b). Similar sex distribution has been reported in several Asian dengue studies, including work by Anker & Arima, 2011 and where higher male exposure during daytime outdoor activity was suggested. Ooi et al., 2006 reported comparable male predominance in Singapore, whereas Yew et al., 2009 proposed that higher reporting among men may also reflect occupational requirements for medical certification. Although clear gender differences were observed, formal statistical significance testing was not performed in the present study and therefore interpretation remains descriptive.

### 3.4 Correlation with Environmental and Socioeconomics Factors

Spearman correlation analysis showed that night-time light (NTL) and the Modified Normalized Difference Water Index (MNDWI) were positively associated with dengue case occurrence, suggesting that urbanization intensity and surface water conditions may be relevant to the observed spatial pattern. Nighttime land surface temperature (LSTN) showed a slightly stronger positive association with dengue cases than daytime temperature (LSTD), indicating that nighttime thermal conditions may be more closely aligned with the observed pattern than daytime temperature. In contrast, vegetation density (NDVI) and cumulative annual precipitation were negatively correlated with case numbers. At the monthly scale, precipitation showed a positive association with dengue case occurrence, indicating a seasonal relationship between rainfall variability and reported dengue cases. These relationships are summarized in Fig. 8A and 8B, which present annual and monthly correlation patterns for the selected environmental and socioeconomic variables.

**Figure 8.**
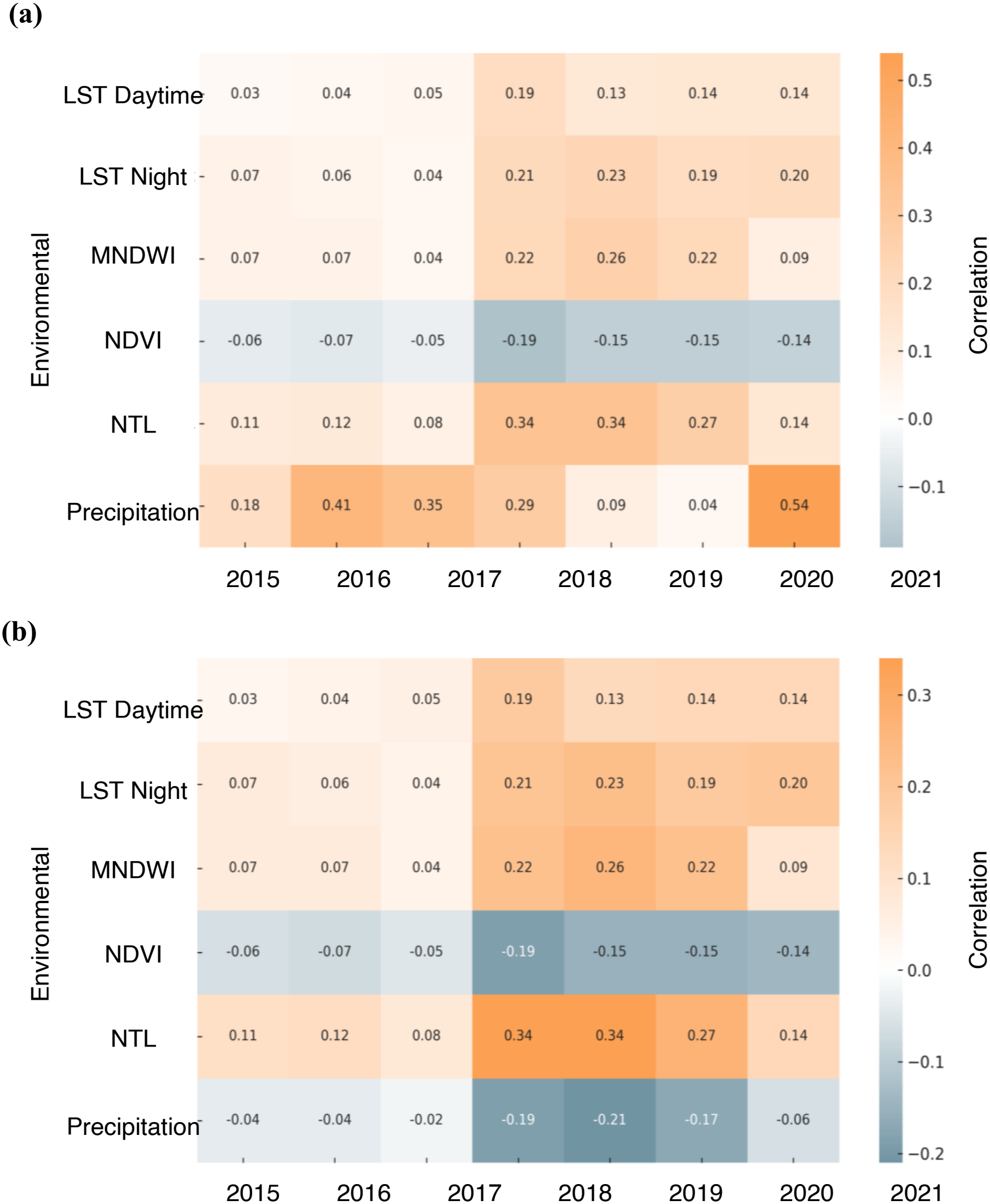
Spearman correlation between dengue cases and environmental and socioeconomic variables in Kolhapur district: (a) annual aggregated data for 2015–2021 and (b) monthly correlation patterns. Positive and negative coefficients indicate the direction of association between dengue cases and the selected variables.

## 4. Discussion

### 4.1 Main Findings and Comparison with Previous Studies

This study examined the relationships between climatic, environmental, and socioeconomic factors and dengue fever incidence in Kolhapur district, Maharashtra, India, from 2015 to 2021, revealing marked spatial and temporal variability in transmission patterns. Land surface temperature emerged as an important environmental correlate, with nighttime temperature (LSTN) showing a slightly stronger association with dengue case occurrence than daytime temperature (LSTD). This pattern suggests that nocturnal thermal conditions may be more closely aligned with local dengue occurrence than daytime temperature under the environmental setting of Kolhapur. This observation is consistent with previous studies that have highlighted the importance of minimum or nighttime temperature in influencing dengue transmission(Withanage et al., 2018).

The Modified Normalized Difference Water Index (MNDWI) also showed a positive association with dengue cases. Previous studies have reported mixed results for water-related indicators, with some investigations documenting weak or context-dependent relationships, whereas others have shown that surface water conditions may contribute to dengue-prone environments under specific ecological settings(Tian et al., 2016). In Kolhapur, localized stagnant water accumulation during monsoon and post-flood periods may partly explain the positive association observed with MNDWI.

In contrast, the Normalized Difference Vegetation Index (NDVI) exhibited a consistently negative correlation with dengue across all study years, indicating that higher vegetation density tended to coincide with lower dengue incidence. This finding aligns with some previous studies but differs from others that reported positive vegetation-related associations(Pham et al., 2020). Such differences suggest that vegetation effects on dengue transmission remain highly context dependent and may vary according to vegetation type, settlement density, land-use patterns, and mosquito habitat characteristics.

Precipitation patterns revealed a dual relationship: annual rainfall showed a negative spatial association with dengue incidence, whereas monthly rainfall demonstrated a positive correlation with dengue case occurrence. This suggests that short-term seasonal rainfall may generate temporary breeding habitats, while excessive or prolonged rainfall may reduce larval survival through flushing effects, a pattern also discussed in time-series dengue studies from Southeast Asia(Pham et al., 2020). The finding also indicates that rainfall alone does not determine dengue burden and that its influence likely interacts with additional local factors such as settlement structure, drainage, and infrastructure.

Night-time light (NTL), used as a proxy for urbanization and human activity intensity, showed the strongest positive association with dengue case occurrence. This suggests that urban expansion, concentrated human activity, and built-up environments may be closely linked to the observed spatial concentration of dengue cases. Similar patterns have been reported in studies where socioeconomic and urban indicators helped explain dengue variation beyond climatic variables alone(Zhou et al., 2019; Tian et al., 2022).

Annual dengue incidence showed pronounced fluctuation during the study period, with major peaks in 2018 and 2019 followed by a sharp decline in 2020–2021. The substantial rise during 2019 coincided with severe regional flooding, which may have increased mosquito breeding opportunities through prolonged water stagnation. However, the present analysis does not establish a direct causal relationship between flooding and dengue incidence. Likewise, the decline observed during 2020–2021 may reflect indirect effects of the COVID-19 period, including interruption of vector surveillance activities, altered healthcare access, and diagnostic overlap between febrile illnesses, although these factors were not directly evaluated in the present study.

Spatially, urban talukas, particularly Karveer, consistently recorded the highest dengue burden, highlighting the persistent concentration of cases in the urban core. However, increasing case occurrence in peri-urban and rural talukas suggests that dengue was not confined to the urban center alone. This broader spatial spread may reflect changing land use, peri-urban development, transport connectivity, and household water storage behavior. Demographic analysis further showed that the highest number of cases occurred in the 20–30-year age group, while males accounted for the majority of reported cases. This pattern may reflect greater occupational and daytime exposure among economically active individuals, although the present study did not directly test these behavioral explanations.

### 4.2 Data and Methodological Uncertainties

Several data and methodological uncertainties should be considered when interpreting the findings of this study. First, some of the remote sensing datasets used in the analysis were available at relatively coarse spatial resolution, particularly precipitation and population density products, which may reduce sensitivity to fine-scale environmental variation within talukas. Second, optical satellite-derived variables such as NDVI and MNDWI may be affected by cloud cover, atmospheric conditions, and temporal compositing choices, which can influence the representation of local surface conditions.

Third, geocoding was based on available residential address information from surveillance records, and incomplete or generalized addresses may have introduced positional uncertainty, especially in rural settings. However, because the principal analysis was conducted at the taluka scale, the influence of minor location errors on broad spatial interpretation is likely to be limited. Fourth, the temporal structure of the analysis relied mainly on annual environmental summaries and direct monthly comparison, while lagged climatic effects were not explicitly modelled. Since dengue transmission often responds to delayed rainfall and temperature conditions, this remains an important source of analytical uncertainty.

Finally, the study relied mainly on Spearman correlation and hotspot analysis. These methods are useful for exploratory spatial epidemiology and for identifying broad associations and clustering patterns, but they do not capture complex multivariate interactions and should not be interpreted as evidence of causality.

### 4.3 Limitations and Future Directions

The present study has several limitations. First, taluka-level comparisons were based primarily on raw case counts rather than population-standardized incidence rates, which limits direct comparison of dengue burden across administrative units with different population sizes. Second, although geocoded case data allowed spatial analysis, the place of residence may not always represent the true place of infection. Third, the study used an exploratory correlation-based framework and did not incorporate multivariate regression, machine learning, or lag-based climatic modelling, all of which may improve identification of the combined environmental and socioeconomic influences on dengue transmission.

In addition, the study did not include field entomological observations, household water storage data, vector control intensity, or drainage microstructure, all of which may influence local dengue risk. Future studies should therefore incorporate population-standardized incidence rates, finer-resolution climatic and demographic datasets, and lag-based or multivariate modelling approaches. Integration of field entomological surveys, infrastructure-related variables, and predictive modelling frameworks would further strengthen dengue risk mapping and support more robust early warning systems at sub-district scale.

## 6. Conclusions

This study examined the spatiotemporal distribution of dengue incidence in Kolhapur district, Maharashtra, India, from 2015 to 2021 by integrating laboratory-confirmed dengue case records with remotely sensed environmental variables and socioeconomic proxies. The findings showed marked temporal fluctuation, with major outbreak phases in 2018 and 2019, clear monsoon and post-monsoon seasonal concentration, and persistent spatial clustering in the urban core, particularly in Karveer taluka. Positive associations with night-time light intensity, surface water conditions, and nighttime land surface temperature, together with negative associations with vegetation cover and annual precipitation, indicate that dengue occurrence in Kolhapur is shaped by interacting climatic, hydrological, and urbanization-related conditions.

The study also highlighted the value of geospatial analysis for identifying environmentally favorable settings for dengue transmission at the taluka level. Although the analytical framework was exploratory and several methodological limitations remain, the results demonstrate the usefulness of combining surveillance data with remote sensing indicators to support localized dengue surveillance and vector-control planning. Future work should incorporate population-standardized incidence rates, lag-based climatic modelling, finer-resolution environmental datasets, and multivariate or predictive approaches to strengthen dengue risk assessment and early warning at sub-district scale.

## Data Availability

The environmental and geospatial datasets used in this study are publicly available from their respective sources, as described in the manuscript. The dengue surveillance data were obtained with permission from the relevant hospital authorities. Access to these data is subject to approval from the respective data-providing institution.

## 7. Authors Declaration

The authors declare that they have no competing interest.

## 8. Authors Contribution

SNG and PK has equal contribution in the paper. PK, HS, SS and RA conceived and designed the experiment. SNG, PK, HS and RA has performed the experiments, data collection and data analysis. PK, HS, SS has written the manuscript and prepared the figures. PK, HS, SS, RA has done critical analysis of the paper. All authors contributed to the article and approve the submitted version.

## 9. Acknowledgment

SNG is supported by the Japan Student Services Organization (JASSO) at Hokkaido University. We acknowledge the support of District Malaria Office, Kolhapur, Maharashtra, India for providing us data and assisting us during the study. We acknowledge the support from the Hokkaido University in supporting us to pursue the study.

## 10. Clinical trial number

Not applicable.

## Supplementary Information

**Figure S1.**
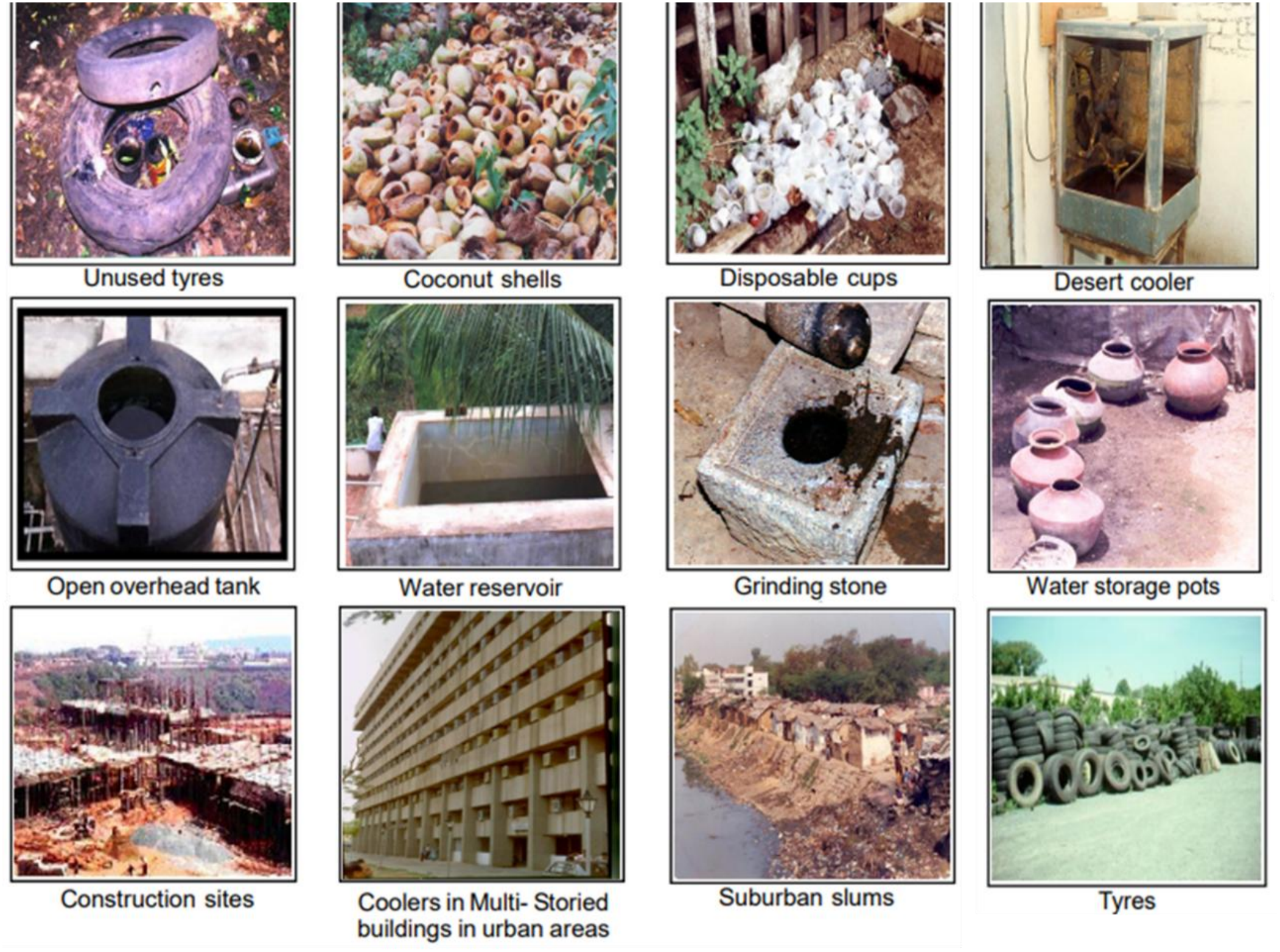
Common breeding sites of *Aedes aegypti*. Source: NCVBDC, Directorate General of Health Services, Ministry of Health and Family Welfare, Government of India.

**Figure. S2.**
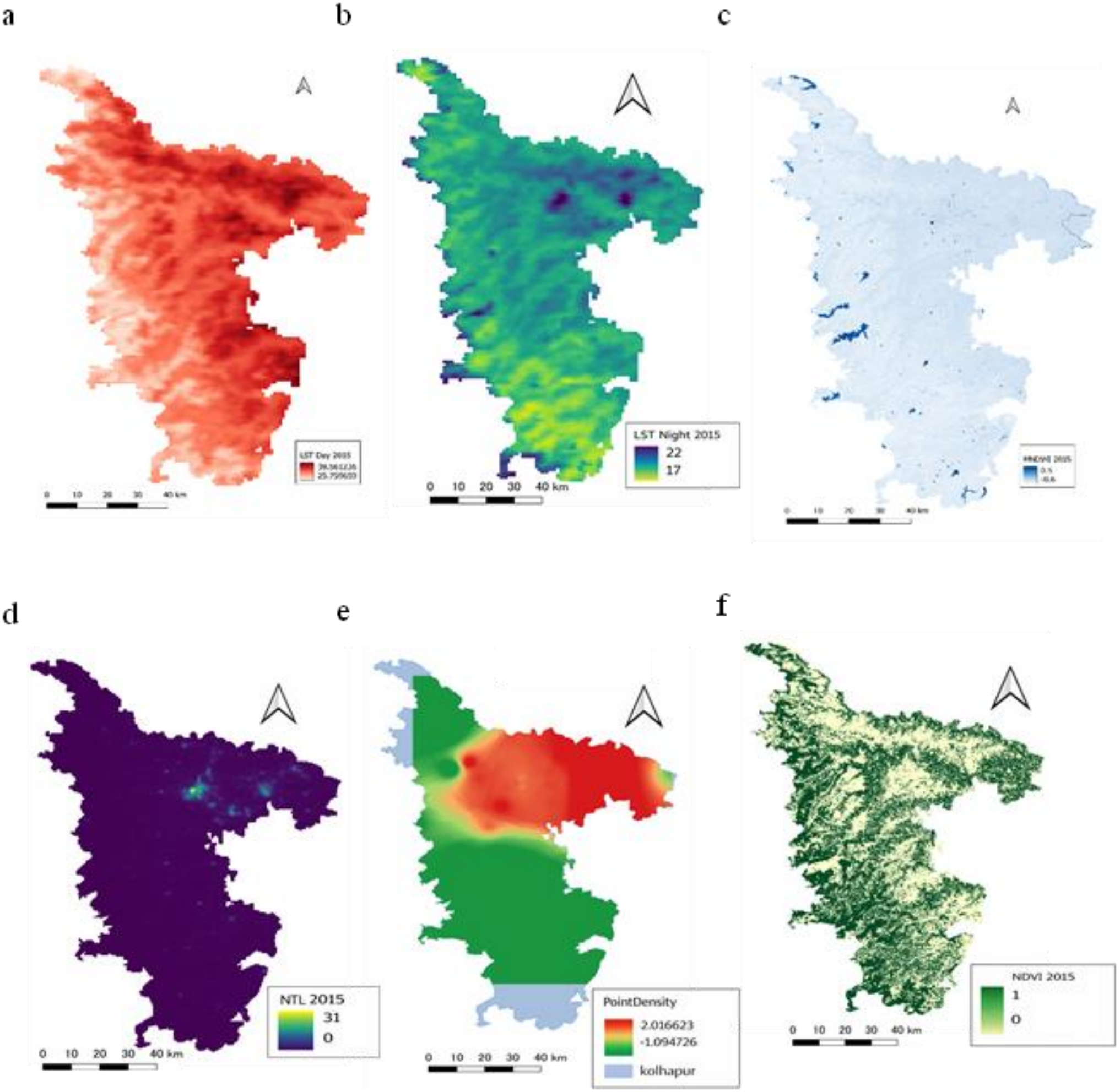
Spatial distribution of environmental and socioeconomic variables in Kolhapur district for 2015: (a) daytime land surface temperature (LSTD), (b) nighttime land surface temperature (LSTN), (c) Modified Normalized Difference Water Index (MNDWI), (d) night-time light (NTL) intensity, (e) dengue case point density, and (f) vegetation cover (NDVI).

**Figure S3.**
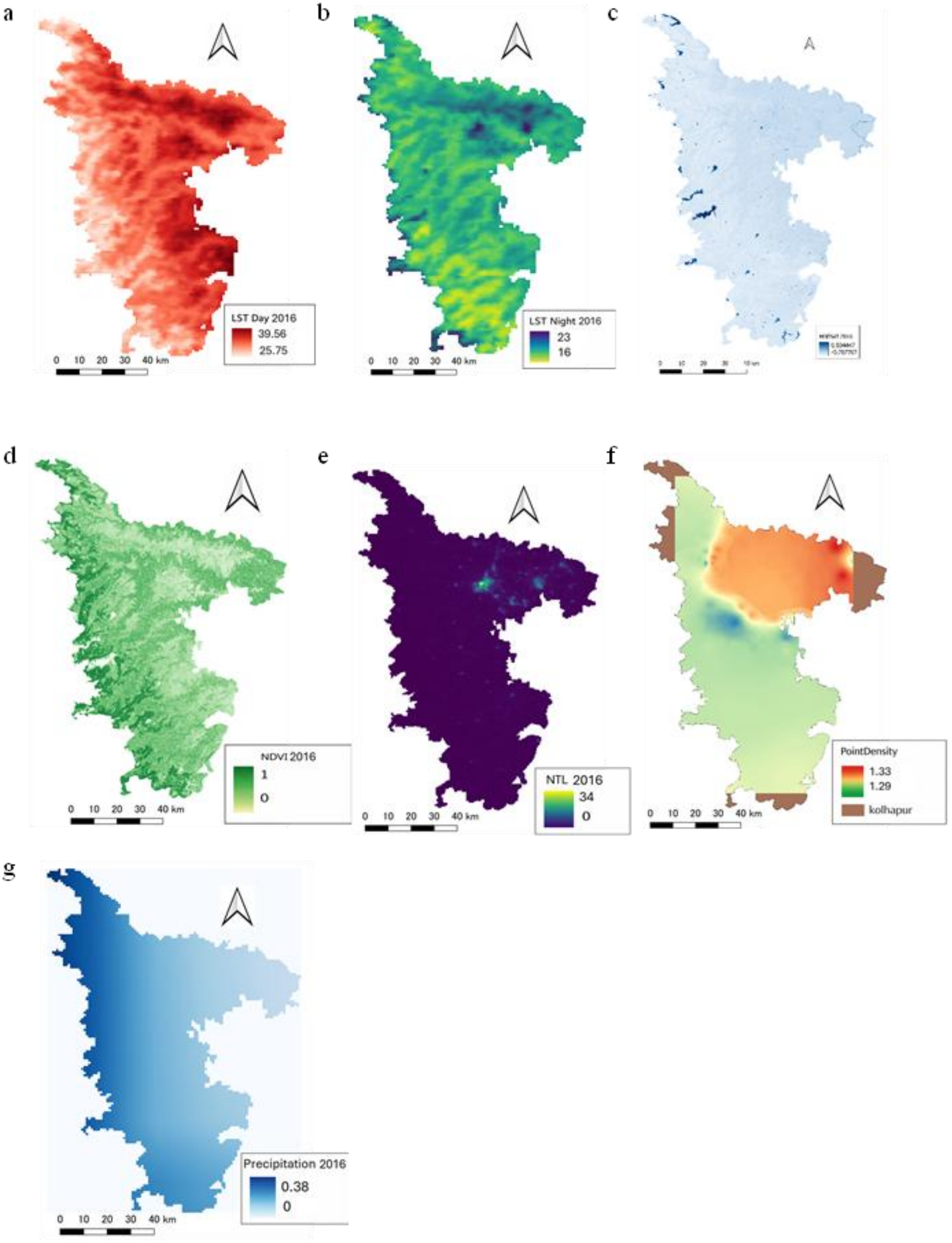
Spatial distribution of environmental and socioeconomic variables in Kolhapur district for 2016: (a) daytime land surface temperature (LSTD), (b) nighttime land surface temperature (LSTN), (c) Modified Normalized Difference Water Index (MNDWI), (d) Normalized Difference Vegetation Index (NDVI), (e) night-time light (NTL) intensity, (f) dengue case point density, and (g) precipitation.

**Figure. S4.**
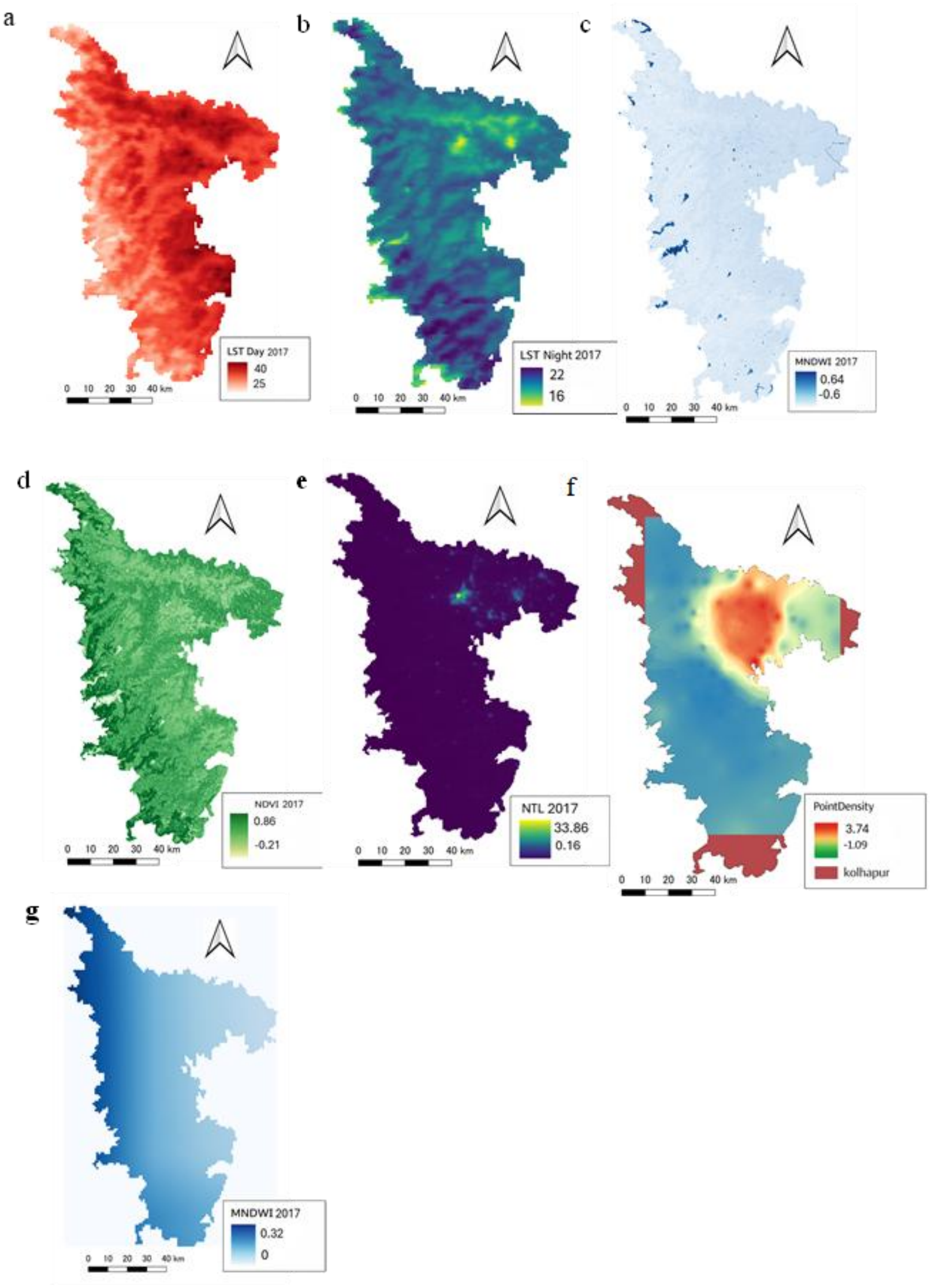
Spatial distribution of environmental and socioeconomic variables in Kolhapur district for 2017: (a) daytime land surface temperature (LSTD), (b) nighttime land surface temperature (LSTN), (c) Modified Normalized Difference Water Index (MNDWI), (d) Normalized Difference Vegetation Index (NDVI), (e) night-time light (NTL) intensity, (f) dengue case point density, and (g) precipitation.

**Figure S5.**
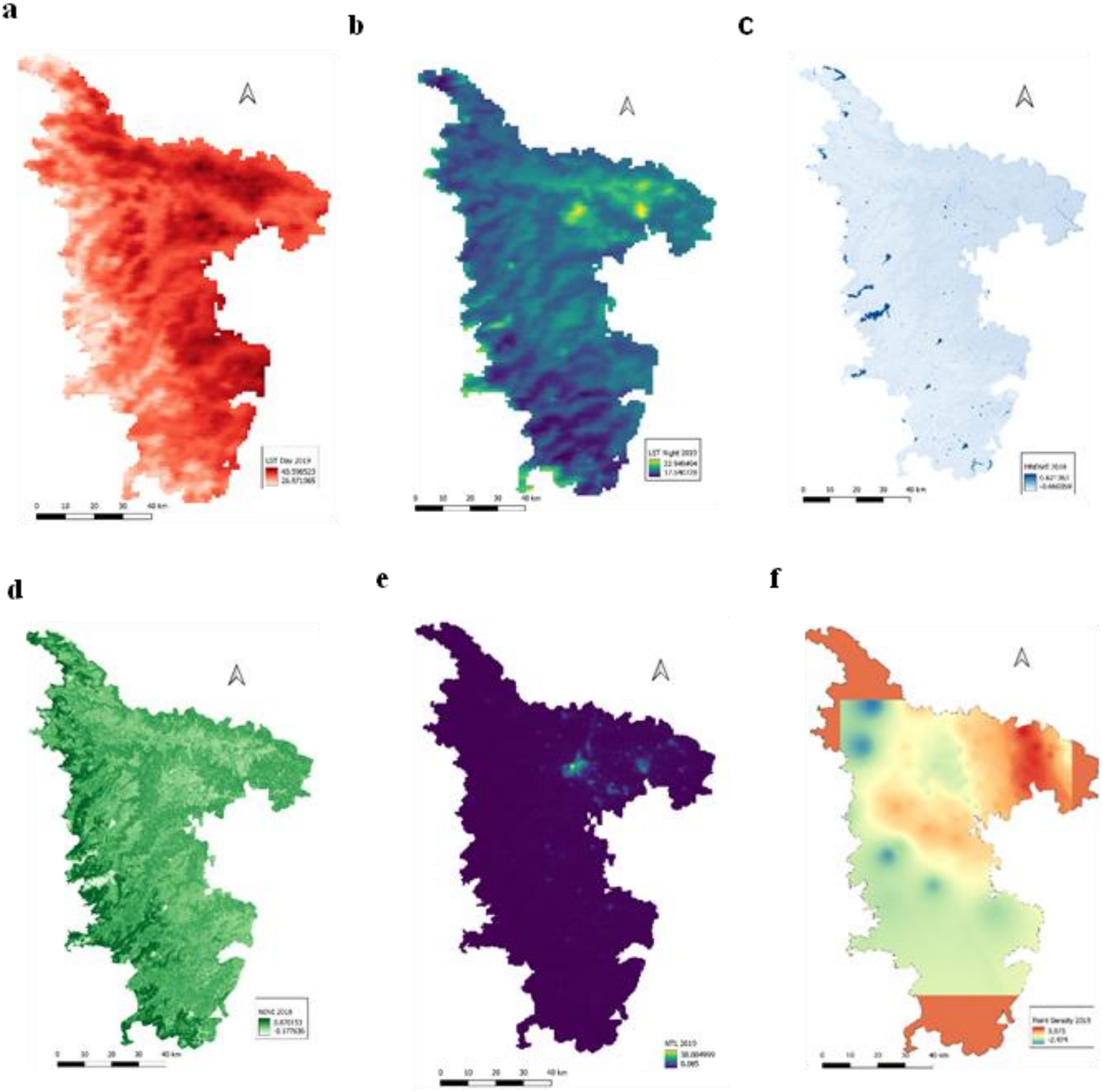
Spatial distribution of environmental and socioeconomic variables in Kolhapur district for 2019: **(a)** daytime land surface temperature (LSTD), **(b)** nighttime land surface temperature (LSTN), **(c)** Modified Normalized Difference Water Index (MNDWI), **(d)** Normalized Difference Vegetation Index (NDVI), **(e)** night-time light (NTL) intensity, and **(f)** dengue case point density.

**Figure S5.**
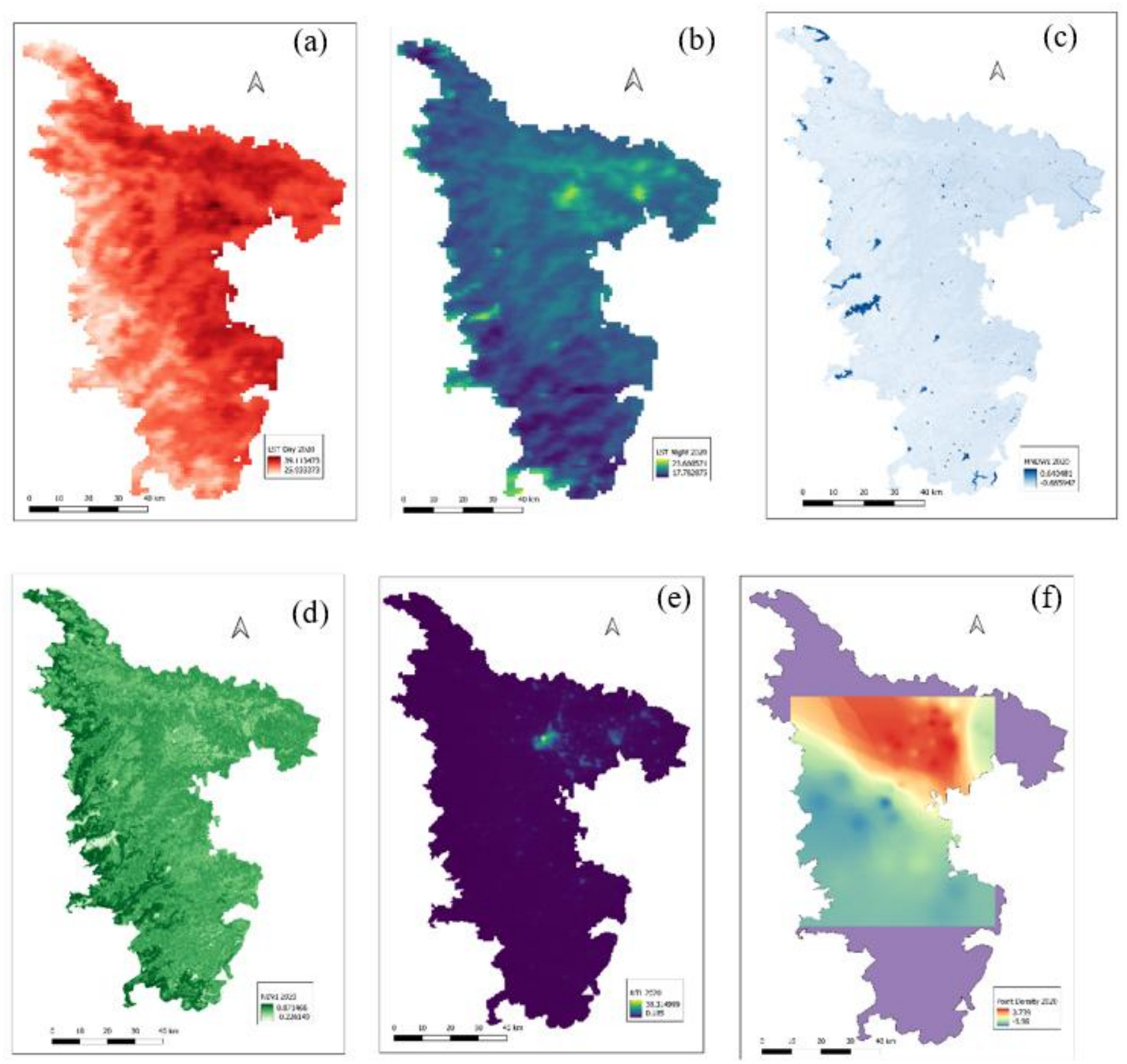
Spatial distribution of environmental and socioeconomic variables in Kolhapur district for 2020: **(a)** daytime land surface temperature (LSTD), **(b)** nighttime land surface temperature (LSTN), **(c)** Modified Normalized Difference Water Index (MNDWI), **(d)** Normalized Difference Vegetation Index (NDVI), **(e)** night-time light (NTL) intensity, and **(f)** dengue case point density.

**Figure S7.**
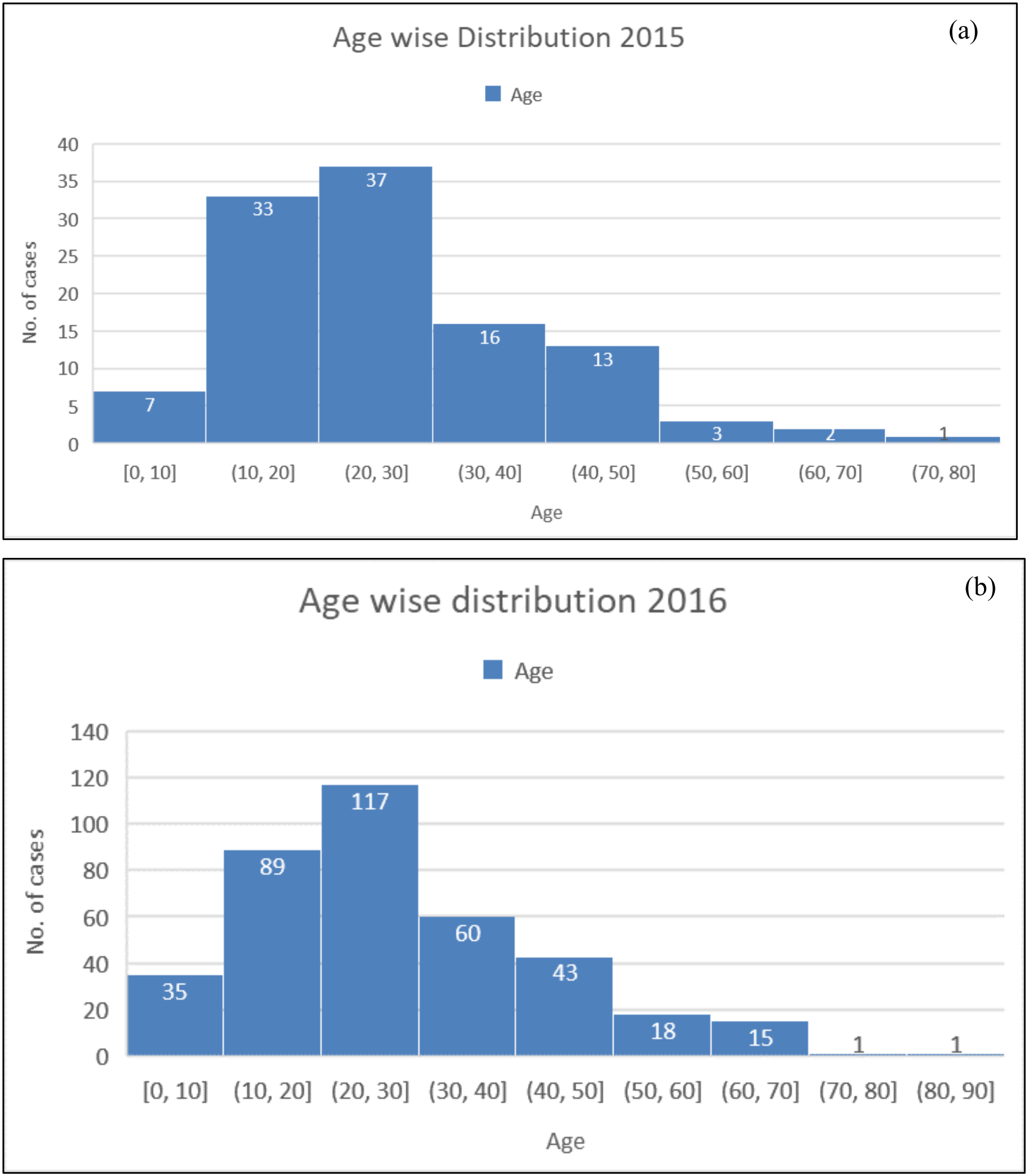
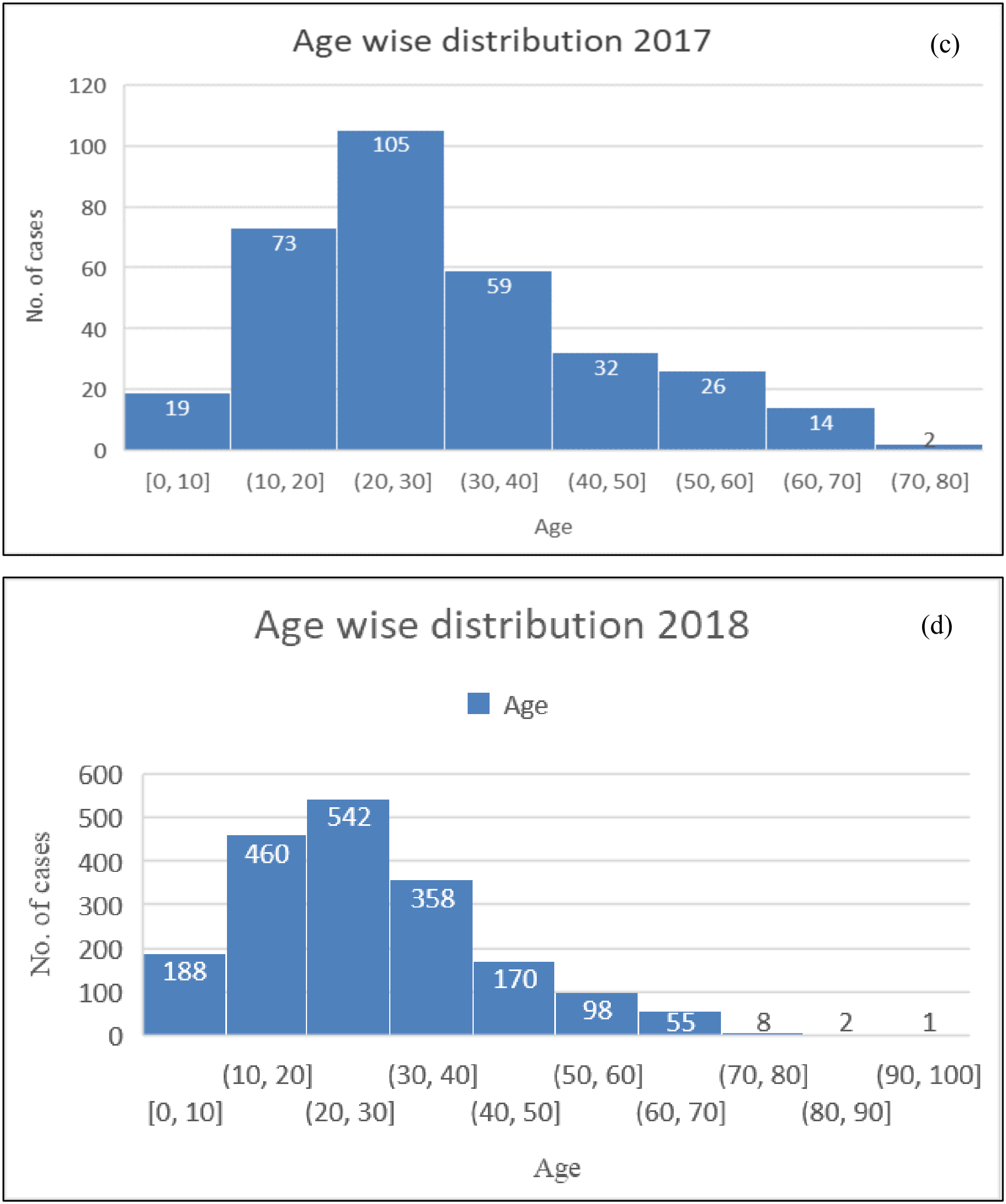
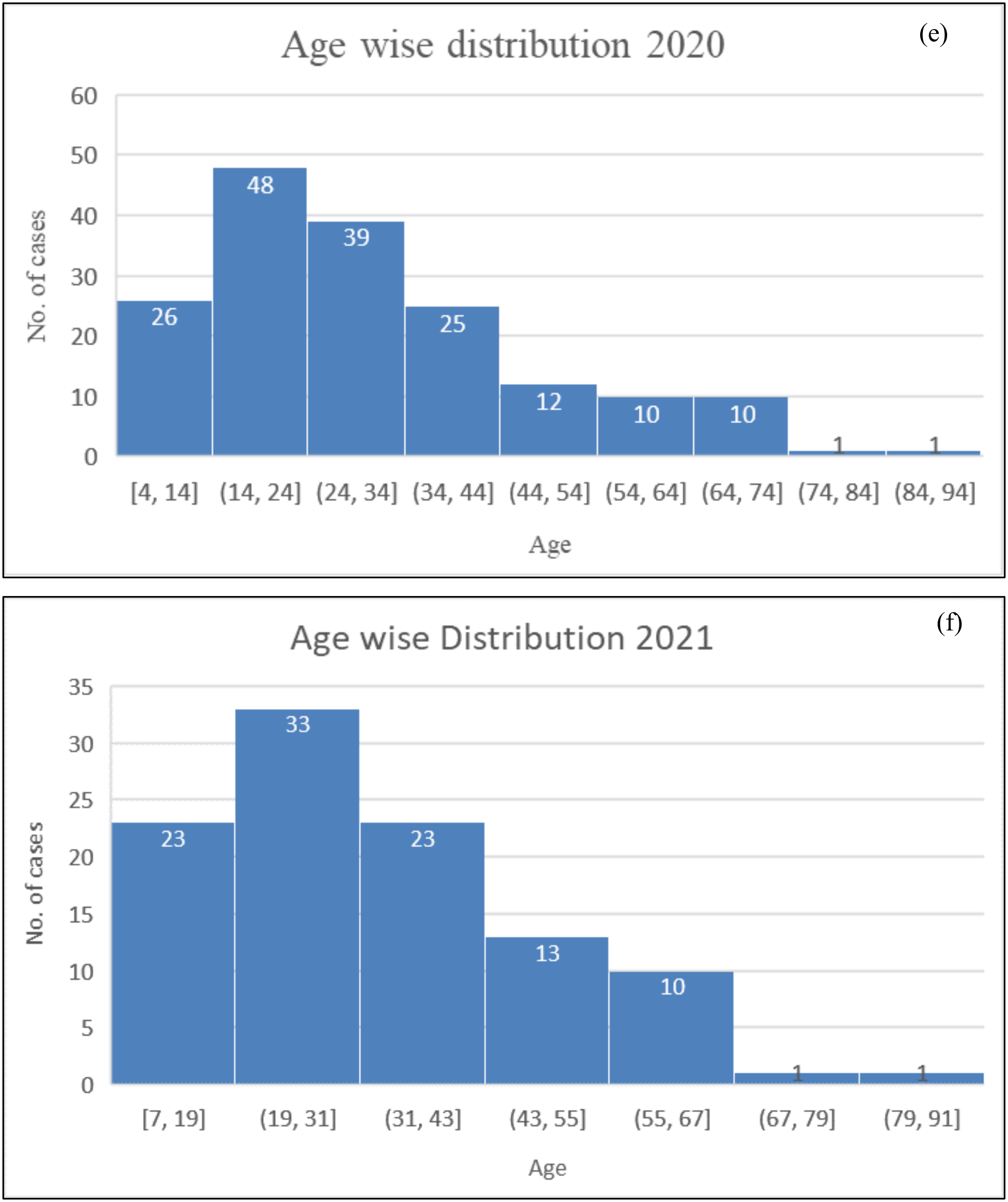
Age-wise distribution of dengue cases in Kolhapur district for (a) 2015, (b) 2016, (c) 2017, (d) 2018, (e) 2020, and (f) 2021.

